# Learning from participants: A multi-site qualitative study of lived experience with bipolar I disorder to guide the BD^2^ learning health network

**DOI:** 10.64898/2026.12.21.26371196

**Authors:** Jessica M. Lipschitz, Sofia J. Gerlein, Megan Shanahan, Katherine E. Burdick, Peehu Chhabra, Mary Beth Cogan, Christine R. Grimm, Kay R. Jamison, Kathryn E. Lewandowski, Brittany Wolff, Christina C. Klein, Alexandra H. Vinson

## Abstract

**Background:** Lived experience should guide efforts to improve care for bipolar disorder (BD). This qualitative study characterized lived experience in adults with bipolar I disorder from the multi-site Breakthrough Discoveries for thriving with Bipolar Disorder (BD^2^) cohort, which is embedded in a learning health network (LHN).

**Method:** We analyzed a site-stratified sample of 60 qualitative interview transcripts drawn from the BD^2^ baseline visit. We applied rapid qualitative analysis methodology to identify themes within five domains: negative and positive experiences living with BD; negative and positive experiences receiving treatment for BD; and non-treatment-related sustaining factors.

**Results:** Although the most common response was that living with BD was characterized by social difficulties and limited control over mood and behaviors, some participants reported interpersonal benefits, high self-awareness, and vitality. Negative treatment experiences included negative impacts of medication, lack of agency in treatment, hospitalization as traumatic, difficulty accessing treatment and dissatisfaction with the quality of care. Positive treatment experiences included treatment relationships, consistency in treatment team, and effectiveness of medication, psychotherapy and hospitalization. Non-treatment sustaining factors included connections with others, healthy living, and engaging with meaningful identities.

**Limitations:** Participants were highly educated, recruited through academic centers, and selected by recruitment recency, which may limit transferability.

**Conclusions:** Themes point to cross-cutting priorities for care improvement: strengthening connectedness and agency, improving access, shortening the path to diagnosis and effective treatment, and supporting meaningful identities. These findings, drawn directly from BD^2^ participants, will guide BD^2^ LHN improvement initiatives driven by lived experience priorities.

## 1. Introduction

Bipolar disorder (BD) is a chronic illness characterized by recurrent mood episodes that often necessitate lifelong treatment and self-management. Navigating BD treatment—from getting an accurate diagnosis to accessing treatment to achieving sustained symptom remission—can be difficult (Gignac et al., 2015; Merikangas et al., 2011; Scott et al., 2022). Additionally, individuals with BD face challenges ranging from stigma to incomplete functional recovery (Latifian et al., 2023; Perlis et al., 2006; Tohen et al., 2003). Given the breadth of these challenges, identifying priorities for initiatives to improve the lives of individuals with BD is difficult. Deepening our understanding of lived experience could clarify which areas are most important to those living with BD.

Qualitative methods are a valuable approach for understanding the lived experiences of individuals managing chronic health conditions, including BD. These methods offer insights into the personal, social and contextual factors that shape experiences of illness and perspectives on care (Eassey et al., 2020; Shelton et al., 2022). They can also identify participants’ unmet needs and treatment-related priorities to inform patient-centered care innovation (Demain et al., 2015; May et al., 2025).

Most qualitative studies of BD have been fairly narrow: examining a single facet of experience, such as areas of distress or experiences with one treatment strategy (e.g., pharmacotherapy, psychotherapy, or self-management; Aksoy and Gökalp, 2025; Davenport et al., 2019; Warwick et al., 2019). Broader qualitative studies still tend to focus on small samples from one setting, limiting the diversity of experience captured (Ponticiello et al., 2025; Siegel-Ramsay et al., 2023; Vallarino et al., 2019). Few have examined multiple aspects of lived experience within one sample drawn from multiple treatment and geographic settings, which is necessary to identify priorities that cut across domains of experience.

The Breakthrough Discoveries for thriving with Bipolar Disorder (BD^2^) initiative conducted qualitative interviews as part of the Integrated Network of BD^2^ (IN-BD), which entails a multi-site prospective longitudinal cohort study that is embedded within a learning health network (LHN; Altimus et al., 2023; Savitz et al., 2025). We sought to understand participants’ reflections on living with BD, their positive and negative experiences of receiving treatment for BD, and the factors that help sustain them during difficult times. By understanding these facets of lived experience within the BD^2^ cohort, our goal was to draw broad conclusions about impactful directions for subsequent care innovation efforts.

## 2. Methods

### 2.1 Study design

This qualitative study was embedded within IN-BD. The qualitative interview data analyzed in this paper was collected as part of the multi-day baseline study visit for the first wave of recruitment across the inaugural six sites (for additional information, see Baxi et al., 2025).

### 2.2 Ethical approval

A Central Institutional Review Board at the Biomedical Research Alliance of New York (BRANY) approved this study (Protocol BD2IN-LCP-100). Written informed consent was obtained prior to study procedures, including the qualitative interview.

### 2.3 Participants & Recruitment

Inclusion criteria in the parent study were: (1) Age 18-80; (2) Bipolar I disorder (BDI) diagnosis per the Structured Clinical Interview for DSM-5 Disorders Research Version (SCID-5-R; First et al., 2015); (3) Ability to provide written informed consent; (4) English-speaking; (5) Mood and related symptoms that are stable enough to participate in the protocol based upon clinician’s/site investigator’s judgement. Individuals were excluded from the parent study for presence of any unstable medical disorder that, at the discretion of the site investigator, would substantially interfere with participation.

Recruitment strategies applied in the parent study were multi-faceted and dictated by the specific environment at each site. Strategies included: recruitment through electronic health records, health system patient and provider portals and messaging systems, institution websites, research databases/registries, inpatient and outpatient clinical care settings, advertising, and community-based programs aimed toward recruitment of participants.

### 2.4 Procedures

Interviews followed a semi-structured guide developed by the BD^2^ leadership team. Probe questions asked about positive and negative experiences of living with BD, positive and negative treatment experiences, and what has helped participants sustain themselves during difficult times.

All interviews were conducted by masters- or bachelors-level study staff trained in qualitative interviewing using educational guides from the BD^2^ leadership team and supervised by site staff. All interviews were recorded and transcribed verbatim. Prior to data analysis, authors JML and MS reviewed each transcript in full and redacted any identifiers.

The qualitative interview was conducted at the baseline visit for approximately the first 100 participants recruited at each of the six inaugural sites. Given our analytic approach and the quantity of qualitative interview data available, we selected a subset of the available data for analysis. Selection occurred toward the end of each site’s 100-participant, initial recruitment wave. We applied a site-stratified sampling approach (N=10 from each site). For practical reasons, within-site selection was based on recruitment recency (i.e., the 10 most recently enrolled participants from each site at the time of selection). This identified 60 transcripts that were included in analyses.

### 2.5 Analyses

We used rapid qualitative analysis (Hamilton and Finley, 2019), an efficient method that supports timely translation of findings into policy and practice (Hamilton, 2013) and yields results comparable to traditional qualitative approaches (Gale et al., 2019; Taylor et al., 2018).

First, a subgroup of the authorship team created a templated summary of each interview transcript from our analysis dataset. These summaries were organized by domains that aligned with key questions from the interview guide.

Second, we used these templated summaries to create a matrix in which code domains were included as columns and participants as rows. This visual display of our data allowed us to identify similar and different response patterns across participants. Within each code domain, themes were identified based on repetition and emphasis of common ideas across participants. Conceptually related themes were grouped into categories, and a descriptive label was applied to categories to characterize what unified the themes that were included.

Authors JML, SG, MS, PC, MBC, CRG, CCK, KEL, AHV, and BW participated in a series of discussions to reach consensus on included themes and representative quotes. The analytic team included clinical psychologists, a neuropsychologist, nurses, a medical sociologist, public health professionals, and research staff. Team members discussed how their clinical and research roles might shape interpretation, and disagreements were resolved through discussion until consensus was reached.

## 3. Results

### 3.1 Participants

Our sample included 60 individuals with a DSM-5 diagnosis of BDI. Sample characteristics are presented in Table 1.

**Table 1.** Baseline demographic and clinical data.

| **Characteristic** | ***N*** | **%** | **Min** | **Max** | **Mean** | **SD** |
|---|---|---|---|---|---|---|
| Age (years) | 60 | - | 19 | 74 | 42.10 | 13.61 |
| Sex at birth |  |  |  |  |  |  |
| Female | 36 | 60.0 | - | - | - | - |
| Male | 24 | 40.0 | - | - | - | - |
| Race (selected all that apply) |  |  |  |  |  |  |
| Black | 6 | 10.0 | - | - | - | - |
| White | 50 | 83.3 | - | - | - | - |
| Latino/a/e | 3 | 5.0 | - | - | - | - |
| Asian | 4 | 6.7 | - | - | - | - |
| Native Hawaiian or Other Pacific Islander | 0 | 0.0 | - | - | - | - |
| American Indian or Alaska Native | 1 | 1.7 | - | - | - | - |
| Ethnicity (N/% Hispanic) | 4 | 6.7 | - | - | - | - |
| Education (highest level) |  |  |  |  |  |  |
| Less than high school | 0 | 0 | - | - | - | - |
| High school or equivalent | 4 | 6.7 | - | - | - | - |
| Part of college | 18 | 30.0 | - | - | - | - |
| Graduated 2-year college | 2 | 3.3 | - | - | - | - |
| Bachelor’s degree | 23 | 38.3 | - | - | - | - |
| Part graduate or professional school | 5 | 8.3 | - | - | - | - |
| Completed graduate or professional school | 8 | 13.3 | - | - | - | - |
| Marital status |  |  |  |  |  |  |
| Married/living with someone as if married | 25 | 41.7 | - | - | - | - |
| Widowed | 0 | 0.0 | - | - | - | - |
| Divorced or annulled | 8 | 13.3 | - | - | - | - |
| Separated | 2 | 3.3 | - | - | - | - |
| Never married | 25 | 41.7 | - | - | - | - |
| Employment status |  |  |  |  |  |  |
| Full-time job | 20 | 33.3 | - | - | - | - |
| Part-time job | 16 | 26.7 | - | - | - | - |
| Keeping house or caregiving full-time | 0 | 0.0 | - | - | - | - |
| In school/training | 2 | 3.3 | - | - | - | - |
| Retired | 3 | 5.0 | - | - | - | - |
| Unemployed, looking for work | 6 | 10.0 | - | - | - | - |
| Unemployed, not looking for work | 2 | 3.3 | - | - | - | - |
| Disabled | 11 | 18.3 | - | - | - | - |
| Clinical Features |  |  |  |  |  |  |
| PHQ-9 | 60 | - | 0 | 26 | 8.2 | 6.0 |
| PMQ-9 | 60 | - | 0 | 18 | 6.5 | 5.5 |

*Note.* Min = minimum value; Max = maximum value; SD = Standard Deviation; PHQ-9 = Patient Health Questionnaire-9 measure of depression symptom severity administered on the day of the qualitative interview; PMQ-9 = Patient Mania Questionnaire-9 measure of mania symptom severity administered on the day of the qualitative interview.

### 3.2 Overview

Themes identified are described below and an overview is presented in Table 2. Example quotations are provided in Tables 3-5.

**Table 2.** Summary of Themes Identified.

|  |  |
|---|---|
| **Domain: Negative Experiences Living with BD**<br>Category: Social Difficulties<br>• Difficulty maintaining social relationships<br>• Not acting in socially appropriate ways<br>• Others not understanding<br>• Stigma<br>Category: Limited control over mood and behaviors<br>• Unpredictability of mood<br>• Losing trust in self<br>• Difficulty with role responsibilities<br>• Not able to motivate self during depression<br>• Suicidality<br>• Regretting impulsive behaviors | **Domain: Positive Experiences Living with BD**<br>“No positives”<br>Category: Interpersonal benefits<br>• More empathetic<br>• Diagnosis bringing family closer together<br>Self-awareness<br>Category: Vitality<br>• Energy/productivity<br>• Creativity/passion |
| **Domain: Negative Treatment Experiences**<br>Category: Negative impacts of medication<br>• Side effects<br>• Episodes triggered by medication changes<br>Category: Lack of agency in treatment<br>• “Needing” medication<br>• Wait time to evaluate effectiveness of medications<br>• Feeling like a “guinea pig”<br>Hospitalization as traumatic<br>Category: Difficulty accessing treatment<br>• Finding “good” clinicians<br>• Complications with insurance<br>• Cost of treatment<br>• Unable to access groups<br>Category: Quality of care provided<br>• Desire for team-based care<br>• Delayed diagnosis<br>• Treatment feels impersonal | **Domain: Positive Treatment Experiences**<br>Category: Healing relationships<br>• Therapeutic alliance<br>• Identity-affirming care<br>• Groups with others with BD<br>Consistency<br>Category: Effectiveness of specific components of treatment<br>• Medication<br>• Therapy<br>• Hospitalization |
| **Domain: Other Sustaining Factors**<br>Category: Connections with others<br>• Support system<br>• Reason for living<br>• Casual social interactions<br>• Pets<br>Category: Healthy Living<br>• Routine<br>• Health behaviors<br>• Sobriety | (Other Sustaining Factors Continued)<br>Category: Engaging with meaningful identities<br>• Religion/spirituality<br>• Creative pursuits<br>• Work/career |

**Table 3.** Experiences Living with BD - Quotations Illustrating Key Themes.

| **Theme** | **Example quotations** |
|---|---|
| **Negative Experiences Living with BD** |  |
| *Negative Experiences - Social difficulties* |  |
| *Difficulty maintaining social relationships* | “Bipolar destroyed my life...undiagnosed bipolar...At the end, my life, shambles. Just a shamble of previous addiction and alone. Nobody wants to be around you after burning enough bridges”<br>“I feel like it is harder to maintain solid relationships. That's definitely a big negative for me.” |
| *Not acting in socially appropriate ways* | “I could be at the store, and I could be having—like if they’re out of something on the shelf, and one minute I’m happy going to get it, and then all of a sudden, I’m flying off the handle because they don’t have it in stock—even though it said it was online—and people look at you, and hence, part of the reason why I do online shopping because not only can I not stand [laughs] going to go to the stores anymore, but just my—I never know if I am Dr. Jekyll or Hyde and just don’t wanna deal with that in a public place anymore. I’ve literally yelled at the pharmacist and sworn at him and everything, so it’s not a good image I like to show of myself.”<br>“[I’d] be in the grocery store crying for no reason or at work crying all the time. It's embarrassing. At the gym, and you're just crying.” |
| *Others not understanding* | “It's also very hard to explain to some people who don't know about it just how it affects you.”<br>“...outside of professional support, has been quite difficult simply because [others] don't really understand how it snaps so easily.”<br>“[Mania] is horrible because it's bad for me, but it's bad for my family and they have to see that and they don't understand what's going on.” |
| *Stigma* | “I’m living within something that I feel that I have to hide. I feel there’s a stigma that’s with mental health, but then particularly with BD... I don’t tell people that I have BD. Even members of my family don’t know.”<br>“When I had my diagnosis given to me, I rather have had brain cancer than say that I had a mental illness...Such a stigma. Being written off as being crazy or you’re a troublemaker. |
| *Negative Experiences – Limited control over mood and behaviors* |  |
| *Unpredictability of mood* | “With mood swings and not being able to control them, you disrupt everything—focus, your relationships, your work.”<br>“The negative has been being on an emotional roller coaster with having different feelings such as anger, hostility, and then going to being happy and then sad. It’s just really taken a toll on my life because one minute I can be just fine, and then the next minute something in the same situation can make me very upset, and it takes a toll on my body, my mental state, my family, everything.”<br>“...you’re in a state that you can’t control and so, in a way, you’re just at the whims of your own mind in a way that you can’t regulate. |
| *Losing trust in self* | “Cause when I go into manic episodes, I can be very self-destructive. That first break, I lost a lot of trust in myself and was really afraid of myself”<br>“It’s taken away my identity. It’s taken away my confidence, my ability to rely on myself. It’s taken a lot.”<br>“[describing mixed state] All control of myself is—whatever happens in the next three hours, I have no idea. Could be angry, could be crying, could want to die, could want to kill everybody, not kill, kill but it's a unique rodeo. I never knew I was doing it.” |
| *Difficulty with role responsibilities* | “One thing that this illness has taken away I feel is my ability to think... I can’t structure my thoughts the way that I used to. I can’t argue a point the way that I used to. My vocabulary doesn’t come out the way that it used to.”<br>“Having kids during all of that was both a blessing and a curse because it gave me something that was structured that I had to do which was actually really a good thing, but it was also extremely difficult because I felt like any kind of responsibility was almost impossible.<br>“When I've tried working full-time, I've ended up in the hospital because it's too hard to control and manage that.” |
| *Not able to motivate self during depression* | “Well, the depression ….Probably not being able to finish tasks. I get super—and I don't know if this is because of bipolar, but I get super, super overwhelmed by things. Sometimes I'll look at laundry and go, "Oh, my God, there's no way I can do that."<br>“I would say the most difficult part has been the depression aspect of BD. It’s as people talk about. You don't want to do anything. It could be absolutely crushing. It taints your entire worldview.” |
| *Suicidality* | “I've been through have been very severe depression. I was suicidal. I feel lucky to be here...going through it was hell and literally felt like hell on earth”<br>“I attempted to commit suicide at least five times in this life. Three more intentional than the other ones. I had a flagrant disregard for anything and everything in my life. For a disorder to have the power to take away everything you know about yourself; all of your self-worth, the emotions that you feel about others, how you care about your family. Truly, you're stripped down to your bare bones. It can be so maddening.” |
| *Regretting impulsive behaviors* | “The impulsivity. For me, I would find I would take actions before they registered, especially sexually. It was a big problem. Caused a lot of regret, consequences, and it was very dangerous. I'm lucky I got out of it without diseases, and nobody got hurt.”<br>“And being—I'm trying to think of the word. Impulsive. Just not really thinking before I make a big purchase or something like that. Or spend money that I know I shouldn't be spending.” |
| **Positive Experiences Living with BD** |  |
| *Positive Experiences – “No positives”* |  |
|  | “The negatives definitely outweigh the positive...I don’t know that I can really say there’s anything good about it.”<br>“I can’t really think of any positive aspects.” |
| *Positive Experiences – Interpersonal benefits* |  |
| *More empathetic* | “it's really helped me learn how to be more compassionate towards all people really, but especially people who struggle with mental disorders or illnesses or whatever you want to call them. It's helped me really reframe how I relate to everyone.<br>“I think it allows me to give a lot of love to other people, and have a lot of compassion and empathy... I can relate to a lot of different people when they tell me a statement. They're like, "Oh, okay. I'm feeling this"... That's a gift.” |
| *Diagnosis bringing family closer together* | “I would say one positive thing that's happened to me since my bipolar is actually getting closer to my family. It brought us closer in a lot of ways. Emotionally, definitely brought me and my mom closer. “<br>“That's been really positive to see that the family treats me the same. They're part of my team and not only do they depend on me, but they love me no matter what.” |
| *Positive Experiences - Self-awareness* |  |
|  | “Positive is it's made me become very self-aware because I need to constantly be cognizant of what I'm thinking to try and determine whether or not I’m going into a manic- or depressive episode.”<br>“I think what happens is over time—I'm not saying it's an instantaneous process.... You learned what things work for you. You learned to be more observant of yourself and the things around you; more sensitive to the things that are around you and things that are going on within you. I think that's a positive.” |
| *Positive Experiences – Vitality* |  |
| *Energy/Productivity* | “A positive influence? I love my manias. I embrace [laughter] because of the productivity. I channel it in a certain way.”<br>“...bipolar has been a really big gift for me, honestly. The things that I experience in mania are—it's like water. I feel like I need those experiences. ...it's like there's a part of my psyche that I can't access normally that has all this energy.” |
| *Creativity/Passion* | “I would say creativity-wise, in my depressive episodes, I can become very creative. I try to spend as much time writing, and reading, and painting, or just doing random things as possible. Trying to force myself to get out of the house is a challenge during those times, but it really can be such a beautiful thing.<br>“Well, I think that creativity goes along with the brain that I have, and some of the—and my ability to see the big picture, big visions, ideas like wanting to help build a new city that's based on green and communal living. That's a big thing.” |

**Table 4.** Experiences with Treatment - Quotations Illustrating Key Themes.

| **Theme** | **Example quotations** |
|---|---|
| **Negative Treatment Experiences** |  |
| *Negative Treatment Experiences – Negative impacts of medication* |  |
| *Side effects* | "Lithium, I gained like 50 pounds on it very fast. I was having these leg spasms... I had to have a garbage can next to my desk 'cause I was throwing up so much."<br>“Dealing with medication side effects, yeah, ‘cause they either try to put you on ones that sedate you or make you feel like you’re hungover or whatever. Then I also…don't want to take anything that's going to make me gain weight.”<br>"The side effects, I've got tardive dyskinesia. My hand shakes... It was a disaster." |
| *Episodes triggered by medication changes* | “...my experience is that in the past I've seen a new psychiatrist and maybe after getting out of the hospital and being stabilized, and then they change medications. Then that just doesn't work and I end up back in the hospital in a week or two.”<br>“Like I said, I've been in four times, and it was always a change of medicine.” |
| *Negative Treatment Experiences – Lack of agency in treatment* |  |
| *“Needing” medication* | “That, a lot of times, I wish that I could not have to take pharmaceutical medications. There's been times where I tried to get off of 'em by myself and then ended up in psych hospitals because I always feel like I just don't need meds. I should be able—I get frustrated, I feel like I should be able to control my moods and be normal by myself.”<br>“They push the medicine so hard which I can kind of understand but at the same time, everyone doesn't want to take medicine. Sometimes I just don't want to take medicine to feel like I'm okay.”<br>“I hate taking medicine, period. Just having to take medication.” |
| *Wait time to evaluate effectiveness of medications* | “It's really hard because you spend so much time waiting for medicine to work. Some of them take like four to six weeks. Then you're stuck how you are until it starts working, so it can be very frustrating.”<br>“Most difficult is just getting the medications right. You have to weigh out the side effects with what benefits you're getting, and that takes a long time.” |
| *Feeling like a “guinea pig”* | “Just being a guinea pig with medications.”<br>“I think the trial and error of medication was definitely challenging.” |
| *Negative Treatment Experiences – Hospitalization as traumatic* |  |
|  | “I was hospitalized three times but there's definitely trauma there. I was handcuffed the first time. It was very traumatic. Then being in the hospital every time was a bad experience for me. Not completely, but there was a lot of misunderstanding and I felt being treated sub-humanly almost.”<br>“Acutely the hospitalizations were challenging and scary at times. The mania, going through that was difficult. Being stuck somewhere for three or four days difficult.” |
| *Negative Treatment Experiences – Difficulty accessing treatment* |  |
| *Finding “good” clinicians* | "I've had trouble finding therapy. I've got a great relationship with a psychiatrist right now, so I'm really happy about that."<br>“I feel my therapist didn’t have probably the skills to deal with my BD... I don’t think it was incredibly successful”<br>“Then trying to find providers that are qualified. That's the best way of putting it and understanding the nuances of their certificates, their degrees and stuff, and how you can match that based off of what you're looking for in a provider.” |
| *Complications with insurance* | “It's been difficult to navigate insurance structures and plans. Those changes over time with work.”<br>“I guess there's dealing with the changes in insurance and changes in coverage, and what is covered and how, and navigating the insurance side of things. I feel like I know how to do it now, but it's a lot to—it can be a lot, especially if you move cities and you have to re-find—establish care.”<br>“...when I first got diagnosed, the medication they prescribed wasn’t covered by insurance, or wasn’t covered right away or something. It would cost 200 bucks at the [laughter] pharmacy when I first got diagnosed, but then they just switched it, and it was fine, but it was those hassle things are really annoying. |
| *Cost of treatment* | "Even with Medicare, I just signed up for a program because I lost my job so I'm back on disability and none of what they offered me covered mental health. I'm like, "So you're telling me I'm gonna have to pay like"—it's 275 an hour for a social worker to my best recall.”<br>"There are services that, well, yeah, I was able to do TMS for the depression. But I can't access that anymore financially. "<br>“...like ketamine is one of the depression treatments that's available. It's covered by my insurance, but it would still cost me like \$200 a month, so it's not budget friendly. I wish there was no pharmaceutical industry.” |
| *Unable to access groups* | "I don't know, sometimes it's almost like a group thing, like Alcohol Anonymous. It'd almost be fun if you can go in and talk with people that have the similar condition. People don't open up to each other about it at all. I don't know anybody I've ever talked to that said, "Oh, hey, I'm bipolar. This is what I'm dealing with" and kind of thing like that. What if somebody else is dealing with something similar and you guys have a five-minute conversation that could help some."<br>"I've never been in a group. I never met, I know a lot of people have BD, but my therapist back in my hometown was gonna start a group, never did because she couldn't get payment for it. I understand that that's a, whatever the word is, practicality. I think I would have benefited knowing that other people that had BD." |
| *Negative Treatment Experiences – Quality of care provided* |  |
| *Desire for team-based care* | "I think it would be good if it was more—everything was a one stop shop type of thing. It would be nice because it's all in under one roof or one entity would be great. If it was more streamlined in that way.<br>"The psychiatry part, I wish it was more integrated with the therapy part, like the two of them worked together more." |
| *Delayed diagnosis* | “Well, initially I was misdiagnosed as major depression, which SSRIs caused rapid cycling. Stopped treatment because it didn't work, then tried treatment again when I actually got the BD.”<br>“Being misdiagnosed for the longest time and not being on the right meds was difficult…I get frustrated because I feel like if I could’ve been maybe treated a long time ago and been diagnosed correctly, maybe some of my life events would not have happened.” |
| *Treatment feels impersonal* | “I guess I've always felt a little bit like the questions that they ask you, the formula of them just feels a little different than lived experience.”<br>“I feel like they don't bring up the side effects as much and how that impacts treatment. They do ask me about my mood and my sleep, but sometimes I feel like whatever is in literature, they don't always ask what's worked best for me. Things like that.”<br>“It's hard to put you in a box, so everybody's bipolar is different and everybody has to be treated different. Some providers throughout the years have not understood that." |
| **Positive Treatment Experiences** |  |
| *Positive Treatment Experiences - Healing relationships* |  |
| *Therapeutic alliance* | “I would say just finding the right providers, reliable psychiatrists who actually care about me and not just being another number on some sort of XO sheet. Then same thing with therapists, finding a therapist that I can really connect with and grow a relationship with. I think I've had really good luck with that.”<br>“I didn't feel safe with my first psychiatrist. My first therapist didn't really want to talk about the spiritual aspects of it…That left me feeling like, I don't know, or feeling like this thing that was really important that just happened to me that I couldn't talk about…I feel like the psychiatrists and therapists that I've had since then have been more validating...[my current treatment provider] created a really safe place for me to talk about those experiences and not feel like I have to hide anything from her or that she's going to judge me about it. She does a really good job of, helping me to work through how I want to work with the spirituality of my breaks.”<br>“Talking almost helps as much as medication, sometimes, because you're getting out your feelings and people are listening and it's like, "Okay, they listened and understood." |
| *Identity-affirming care* | "It was hard because I'm getting sent [place] to facilities or to meet with people who—they didn't look like me. How can they understand what it is that I'm going through? The cultural conflict right there. It was hard in my younger years, but now that there's also the diversity trainings associated with mental health treatments, that has really been instrumental. Actually getting people in these mental health or behavioral health positions that have contact with our people, that are familiar with [our] culture."<br>"I really enjoy seeing [my therapist]. He's a black man... There's a level of relatability, but there's also that—there's a huge level of relatability in that. I really enjoy going to see him." |
| *Groups with others with BD* | “I think being able to be in a group with other people that have the same diagnoses and seeing how it affects them and what they go through and what they use as their self-help tools and stuff has kind of widened my eyes because this BD I have is hereditary in my family on both sides, so to see—and those individuals have committed suicide on my family, so I never got to know them and I’ve never known exactly what they went through. I can’t ask them for help or what—how to reach out to them and see—to use tools and stuff from them because they’re no longer here, so these groups that I go to actually make it more aware to me and helpful.”<br>“I had an inpatient stay... When I was in that setting, I was surrounded by other people that had their own things that they were navigating themselves. Sitting in that group setting and being able to relate to so many of the people around me. Discuss with them how they're feeling and how I navigated it. Just to give them that, "You got this. We can figure this out together."<br>“I also find groups to be really helpful, not so much for any of the content but just for the kindred of spirits. I love talking to other people with bipolar. It's always a joy and a pleasure to be able to look someone in the eye or however you're doing, to have a conversation with someone and have them know what mania is in a way that no care provider—maybe some care providers, but no person without bipolar or deep experience with it could ever understand what it's like to have been manic and then to not be manic and realize that your certainty about something is not the same as the certainty you have when you were manic.” |
| *Positive Treatment Experiences - Consistency* |  |
|  | “Having that consistency with that psychiatrist for five years was really good. He could actually see my progress over time.”<br>“Well, I was very fortunate that pretty much from, let's say, [Date] of '96 'til 2013-ish, something like that, or maybe even earlier, I don't know—for at least 10 years or so, I had the same doctor for the most part. I'm very thankful that I had that kind of solid, consistent anchor in my treatment for the longest period of time. Not too many people can say the same thing. It's what helped me gain stability to move on from there.”<br>“My psychiatrist has been here at [Clinic]. I've seen a psychiatrist in the regular clinic. The psychiatrist changes every two years, I think it is. I think it's been really helpful seeing someone at [Clinic] because I've been an inpatient here. Then when I've had to come back as an inpatient, having my psychiatrist here—I think it's been really helpful.” |
| *Positive Treatment Experiences - Effectiveness of specific components of treatment* |  |
| *Medication* | “I finally, after starting on medication and seeing Dr. [Name], I finally felt normal. I swear to God, for months I thought I was never again going to be myself after that bipolar diagnosis.”<br>“The Lamictal has also been, that's a more recent med that I'm on and it's been, it changed my brain from feeling like I told him, like hijacked to feeling back to my normal self almost immediately, so it was kind of miraculous.” |
| *Therapy* | ”Going to therapy, talking to the social worker...getting it off my chest or talking about it has been positive.”<br>“For me, I really connect with DBT and CBT. I like to have writing assignments. I like to write because it makes it cognitively aware. It makes me more aware of what's going on. When you write, you're thinking it through. Those are a couple things that have been really useful for me.”<br>"[Therapy has] been dealing with my PTSD... It does seem to be very helpful with my mood regulations. I'm not as irritable. I don't make rash decisions like I used to.” |
| *Hospitalization* | “I needed to be there, because I don't think I would have known—I don't think I would have been treated as quickly if I wasn't in there. I didn't know what I was doing or what was going on. I feel like it was a good stabilizing thing.”<br>”I think that I came out of those hospitalization experiences with a deeper—initially, with an understanding of what my issue was. Then, a better understanding of what medicine can help and what I could do to prevent it from happening again.”<br>"I don’t know if I would be alive if my parents didn’t get me to the hospital. I mean that with everything. I really don’t think I would be here talking to you." |

**Table 5.** Other sustaining factors - Quotations Illustrating Key Themes.

| **Theme** | **Example quotations** |
|---|---|
| *Other Sustaining Factors - Connections with others* |  |
| *Support system* | "Probably just having a good support system that asks me how I'm doing and if I need anything and that they can realize if I'm having an episode, whether it's manic or depressive."<br>"The fact that my husband does so much and sets up my meds and makes sure I take my meds because I wasn’t taking them before or I’d forget or—that helps. Just being able to have someone close to you and share that and they understand, I think that really helps." |
| *Reason for living* | "...my family and the people I love. Knowing what I want to do for them keeps me going. They're definitely a large part of my why."<br>"Family. I mean, now I have grandchildren, finally. Something that I obviously would like to be here for...I would like to be there for them, so being able to take my medicine and go to my appointments and everything and do what I need to do to be here for them is important to me." |
| *Casual social interactions* | "I go out and go to the store, I go to Walmart, I don't go get all my shopping at once, because I like to go out when I can. I have couple of greeters in there, old ladies. You see their faces light up when I see them and they see me and it goes back and forth. Those moments right there take away everything I feel...It just is, it's amazing feeling. Because then I have a five-minute conversation with them and it just—they're happy, I'm happy and no matter what they day is, when you have those moments, you forget about that. All that and what you think and feel is behind you because you're in the moment."<br>"I've been really happy to have a couple friends that I can talk to on the phone at specific times of the day. I know every day in the morning I have a friend who's available, and I can talk to them on the phone, and they'll talk. I'll talk. It's a really bidirectional conversation. Doesn't need to know what I'm doing. Doesn't need to know what I'm struggling with. It's just a connection with another person. " |
| *Pets* | "I like having my pets. I have three dogs, so having them around makes me feel better."<br>"There's been times where if I didn't have my cat or something— my cat, just not because I love him, but because it's something that I have to take care of. Because I wasn't able to have kids... there was times that the only reason that I didn't kill myself was because I knew my cat needed me and that nobody would have knew he was there by himself. " |
| *Other Sustaining Factors - Healthy living* |  |
| *Routine* | "Honestly, the biggest thing for me is routine. I have a very rigid routine. When I miss any part of it, I'm off and that being off starts to snowball to something bigger. It's very important for me. "<br>" I realized doing things in a type of order is also calming for my make up. I’ve heard that I think others with bipolar too. I just have to have this certain kind of routine and I’m good. Yeah. I’m getting all those things. As I get older, routine is better. |
| *Health behaviors* | "Exercising helps a lot. Because sometimes I feel like I just have so much energy or so much anger inside of me, that instead of hurting people, I'll just run until I'm tired."<br>"...waking up early in the mornings, getting my fruits in my diet, gym, exercise. Getting a good regimen for myself has really changed a lot of things for me.”<br>"I think meditation has been really, really helpful for me. I try to meditate every night. Doesn't always happen, but when I do, I feel the difference." |
| *Sobriety* | "Definitely, when I’ve been sober for three and a half years, definitely, that helps a lot, and I think part is just taking my meds more regularly as a result.<br>[In response to “Outside of treatment, what things have been the most helpful in allowing you to manage your BD?”] "Staying completely away from cannabis." |
| *Other Sustaining Factors - Engaging with meaningful identities* |  |
| *Religion/ spirituality* | "I've got good friends. A great church group, strong faith. I already mentioned my support group but my faith has been a big help. The Lord's really looked after me, and there's been a purpose to everything. "<br>"...there's just the faith component to this stuff. Absolutely, without a doubt, if I didn't believe in God; believe in Jesus; if I didn't believe in that stuff, I wouldn't be here. Bar none. Bar none." |
| *Creative pursuits* | "Creative things can be helpful."<br>“I just know how to channel things in a certain direction. I know how to take my day, however it's going, and I know how to channel it into creative energy; to do art or do things like that.” |
| *Work/career* | "Having a job that is somewhat fulfilling, [laughter] I guess, feels like you feel grounded in who you are in a way. It helps me feel grounded in who I am and structuring my days and such around that has been important for me."<br>[In response to “What sustains you during difficult times?”] "A commitment to work and purpose and perspective of life—those things." |

### 3.3 Negative experiences living with BD

#### 3.3.1. Social difficulties

##### Difficulty maintaining social relationships

Participants expressed that BD made their relationships difficult either owing to behaviors exhibited in mania or lower engagement during depression.

##### Not acting in socially appropriate ways

Participants reported struggling with socially inappropriate behaviors including extremely irritable behavior, crying in public settings or conveying grandiosity in professional settings.

##### Others not understanding

Participants expressed that most people do not understand what it is like to have BD. They reported that it can be difficult to explain, even to those who want to understand, like clinicians or family.

##### Stigma

Participants reported believing that mental health diagnoses, especially BD, are stigmatized. Participants reported feeling they cannot tell others about their diagnosis without being “written off” or labeled “crazy.”

#### 3.3.2. Limited control over mood and behaviors

##### Unpredictability of mood

Participants described feeling distress related to not knowing on a given day what their mood state might be, especially since mood lability negatively impacts people around them and important domains of functioning.

##### Losing trust in self

Participants expressed that unpredictable mood state and the associated behaviors have left them feeling that they cannot trust themselves. They indicated never knowing when they will do things that are destructive toward themselves or others.

##### Difficulty with role responsibilities

Participants reported that their most cherished roles— school, work and parenting—were often impossible or overwhelming owing to BD. Some reported opting for less stressful jobs or cutting back hours to avoid episodes. Others reported that tasks feel more difficult due to changes in cognitive functioning.

##### Not able to motivate self during depression

Participants expressed that low motivation in depression is particularly difficult. They reported getting “nothing” done, feeling unmotivated to do even simple routine tasks, and feeling physically weighed down during depressive episodes.

##### Suicidality

Participants reported feeling powerlessness against suicidal thoughts and behaviors. Some participants focused on how bad it feels to be so depressed that you are suicidal (“like hell on earth”). Others articulated distress that suicidal thoughts and behaviors can overpower everything that is important in their life.

##### Regretting impulsive behaviors

Participants highlighted the negative impact of impulsive behaviors involving sex, shopping, gambling, and other activities that “get your adrenaline going.”

### 3.4 Positive experiences living with BD

#### 3.4.1. “No positives”

The most common response, when asked about positive aspects of living with BD, was that there are none. Some of these participants nonetheless described positives later in the interview.

#### 3.4.2. Interpersonal benefits

*More empathetic.* Participants indicated that they are more empathetic toward others because of their experiences with BD, especially toward others going through mental health difficulties. They reported that this makes them more approachable and can strengthen connections.

##### Diagnosis bringing family closer together

Participants described family uniting around supporting them in their journey toward improved mental health and learning that their family loves them unconditionally.

#### 3.4.3. Self-awareness

Participants expressed that BD has forced them to become more self-aware and this has had some benefits insofar as they understand themselves and their emotions better than most people.

#### 3.4.4. Vitality

##### Energy/productivity

Participants reported that they like the energy they sometimes feel because of BD. They described enjoying the feeling of being very focused and productive during periods of (hypo)mania (“like drinking a pot of coffee”).

##### Creativity/passion

Participants reported that their capacity for creativity and/or passion for big projects is tied to mood episodes or part of how their brain works as a result of living with BD.

### 3.5 Negative Treatment Experiences

#### 3.5.1 Negative impacts of medication

##### Side effects

Participants reported struggling with medication side effects, most frequently sedation, brain fog (feeling “like a zombie”) and weight gain. Participants often discussed discontinuing medications due to side effects.

##### Episodes triggered by medication changes

Participants expressed that, when trying to find a medication that works, medication changes have triggered episodes, worsening of symptoms and hospitalizations.

#### 3.5.2 Lack of agency in treatment

*“Needing” medication*

Participants expressed frustration that they have to take medication to control their symptoms. They described this as a loss of agency and wanted to control BD without daily dependence on something outside themselves.

##### Wait time to evaluate effectiveness of medications

Participants were frustrated by how long it took to know whether a new medication was working. They expressed that during this time, you are “stuck how you are” and sometimes, after waiting, they find that the medication is not effective and their only option is to start the process again with a new medication.

##### Feeling like a “guinea pig.”

Participants expressed feeling dehumanized by the trial-and-error process of finding the right combination of medications. They felt medications were being tested on them with little knowledge of what might work.

#### 3.5.3 Hospitalization as traumatic

Participants reported that hospitalization was one of the worst parts of their treatment. They reported experiencing symptoms that felt frightening when hospitalized, not being treated with dignity, and frustration with being unable to leave.

#### 3.5.4 Difficulty accessing treatment

##### Finding “good” clinicians

Participants expressed that it is difficult to find clinicians who are taking new patients (especially psychotherapists). Among available clinicians, participants indicated that it can be difficult to find high-quality providers with specific expertise in treating BD.

##### Complications with insurance

Participants articulated frustration dealing with insurance changes in the context of losing a job, changing jobs or moving, and articulated that this could upend their clinical support and medication options. Participants were likewise frustrated by certain clinicians not taking their insurance and certain services (e.g., couple therapy) or interventions (e.g., Transcranial Magnetic Stimulation; TMS) not being covered.

##### Cost of treatment

Participants articulated that costs add up and can limit treatment options.

One participant stated that free clinics have long waitlists. Additionally, several stated that copays for newer treatment options, such as TMS and ketamine, are prohibitively expensive.

##### Unable to access groups

Participants expressed that they would like to be able to access peer support or psychotherapy groups with others diagnosed with BD, but either cannot find them or they are not conveniently located.

#### 3.5.5 Quality of care provided

##### Desire for team-based care

Participants reported feeling frustrated with siloing of different services and clinicians. They expressed a desire for more coordination between care team members, especially prescribers and psychotherapists. They also expressed a desire for co-located care to help facilitate a more coordinated approach and ease of access.

##### Delayed diagnosis

Participants reported that early misdiagnosis was a major setback for them. Some participants reported receiving treatment before their diagnosis that made symptoms worse. Participants also reported wondering if the trajectory of their lives might have been different if they had received the correct diagnosis and treatment earlier.

##### Treatment feels impersonal

Participants reported a lack of rapport during 15-minute medication check-ins and wished clinicians would express genuine interest in them. They reported that clinicians’ questions tend to feel formulaic and focused on suicide and sleep without invitation to discuss other aspects of their experiences.

### 3.6. Positive treatment experiences

#### 3.6.1. Healing relationships

##### Therapeutic alliance

Participants expressed that they have felt listened to, cared for, and understood by some providers. They valued interacting with clinicians who are nonjudgemental and “care about me.”

##### Identity-affirming care

Participants discussed that they found it valuable to have clinicians with similar race or ethnicity or when they could engage in nonjudgemental exploration of the interaction between BD and their sociocultural identities (e.g., spirituality).

##### Groups with others with BD

Participants reported that in their day-to-day life people they know do not open up to them about living with BD. Intentionally connecting with others with BD who have overlapping experiences has been invaluable.

#### 3.6.2. Consistency

Participants emphasized the value of consistency. Sometimes this meant working with the same clinician for many years. Sometimes it meant a clinic or hospital system where they received most of their treatment, which fostered feelings of continuity between providers and the inpatient and outpatient settings.

#### 3.6.3. Effectiveness of specific components of treatment

##### Medication

Participants discussed the positive impact of medication on symptoms, the relief of finding a medication that works, and the ways in which medication has helped them to feel “normal” or like “myself” again.

##### Therapy

Participants articulated appreciating psychotherapy because it offered a nonjudgemental space to talk about things they could not talk about anywhere else and strategies to identify early warning signs of mood episodes or destructive behaviors. A handful indicated that psychotherapy for PTSD improved their capacity to regulate their mood.

##### Hospitalization

Participants discussed hospitalization as “stabilizing” and the main reason they are still alive. They articulated that hospitalization allowed them to get treatment fast, learn how to prevent symptoms from becoming severe in the future and interact with a group of supportive peers who they could relate to.

### 3.7. Other sustaining factors

#### 3.7.1. Connections with others

##### Support system

A particularly prominent theme was participants discussing members of their immediate support system as helpful during difficult times. Participants reported that friends and family reminded them to take medications, supported them in establishing and sticking with daily routines, and alerted them of early warning signs for an episode. One participant stated that having people around that care about her helps when she starts “not caring about [herself].”

##### Reason for living

Participants expressed that the people that they love—family, close friends, and children—have motivated them to get better and provided a reason for living that kept them from acting on suicidal ideation.

##### Casual social interactions

Participants reported going out to public places just to speak with others (e.g., Walmart greeters) or calling family or friends to engage in everyday conversation helps them lift their mood and stay present.

##### Pets

Some participants noted that their pets helped sustain them by bringing happiness and, at times, giving them a reason to live.

#### 3.7.2. Healthy living

##### Routine

Participants discussed the importance of building routine to manage their BD. Participants indicated that routine is “calming” and that not sticking to a routine can push them into mood instability.

##### Health behaviors

Participants described health behaviors that help them feel calm and stable. Exercise was mentioned most often and was frequently the only behavior named. Others included meditation and mindfulness, yoga, time outdoors, healthy eating, hydration, and a consistent sleep schedule.

##### Sobriety

Participants highlighted sobriety as a vital self-management practice if they want to continue to remain resilient during difficult times.

#### 3.7.3. Engaging with meaningful identities

##### Religion/spirituality

A particularly prominent theme was participants articulating the value of church community as well as their own personal spirituality or connection with God as factors that they lean on during difficult times to stay grounded.

##### Creative pursuits

A less prominent but meaningful theme was participants expressing that they find creative pursuits to be a helpful outlet when they are experiencing difficulties. They reported that activities like writing and art can help them channel the emotional pain.

##### Work/career

Also a less prominent, but meaningful theme was participants expressing that working or their career have been helpful to them. They indicated that not only does work provide a routine, but it gives them purpose and helps them to feel grounded.

## 4. Discussion

This qualitative study examined how individuals with BD experience the illness, its treatment, and what sustains them. Several important takeaways can be drawn from our findings.

### 4.1 Connectedness should be a target of future innovation

The importance of connectedness emerged in every domain. Living with BD brought social difficulties, stigma, and feeling misunderstood, yet some participants described greater empathy and closer family ties. In treatment, impersonal care and unavailable groups caused frustration, whereas therapeutic alliance and groups with others with BD were valued. Outside treatment, connections with others helped sustain participants through difficult periods.

Connectedness is prominent in prior qualitative studies of BD (Ponticiello et al., 2025; Siegel-Ramsay et al., 2023; Vallarino et al., 2019; Veseth et al., 2017; Warwick et al., 2019). Collectively, these findings suggest that connectedness warrants greater emphasis in treatment innovations. Opportunities include expanding access to relationship-based psychosocial treatments, such as family-focused therapy and group psychoeducation (Miklowitz et al., 2021), as well as peer support groups, expanding insurance coverage of couples and family therapy, and public education to reduce stigma. Framing connectedness as a central pillar of wellbeing and treatment satisfaction might help identify additional opportunities to foster it.

### 4.2 Loss of control and agency was central to negative experiences

Two related losses ran through negative experiences. In living with BD, participants described limited control over their own mood and behavior, to the point of losing trust in themselves. In treatment, they described limited agency: depending on medication, waiting to learn whether it worked, feeling like a “guinea pig,” and being unable to leave the hospital. A qualitative meta-synthesis likewise identified loss of agency and control as among the most challenging aspects of living with BD (Warwick et al., 2019). Participants also showed how both can be rebuilt. Routine, health behaviors, sobriety, and learning early warning signs in psychotherapy were valued as ways of managing BD themselves. Treatment innovation should therefore support control through self-management tools, such as personalized relapse-prevention plans built on individual early warning signs, and agency through shared decision-making (see 4.5).

### 4.3 Access is a problem

Difficulty accessing treatment was a prominent theme, even in a sample recruited through major medical centers with bipolar treatment clinics. Themes related to treatment access replicated many concerns identified in prior studies (Cerimele et al., 2019; Madden et al., 2021; Meiselbach et al., 2024; Siegel-Ramsay et al., 2023). Given the types of access concerns identified, stepped care models that use psychotherapy groups and escalate to one-on-one therapy during periods of more severe symptoms may help (Boyd et al., 2019; Sylvia et al., 2026). Similarly, digital mental health interventions could provide lower-cost and easier-to-find behavioral health support (Nielssen et al., 2023).

### 4.4 *Precision medicine is needed to shorten* the path to diagnosis and effective treatment

Several themes related to negative treatment experiences pointed to the potential value of precision medicine in BD. Participants expressed frustrations with medication trial-and-error processes, including side effects, episodes triggered by medication changes, wait time to evaluate effectiveness, and feeling like a “guinea pig”. Participants also reported that delayed diagnosis had major repercussions. The personal cost of delayed diagnosis and time required to identify effective medications have been highlighted in prior quantitative and qualitative BD research (Jain et al., 2022; Keramatian et al., 2025; Proudfoot et al., 2009; Siegel-Ramsay et al., 2023).

Together, these findings emphasize the importance of shortening time to diagnosis and effective treatment. Existing approaches include: systematic screening for BD in people presenting with depression; risk models using routinely collected clinical data to flag patients at elevated risk of BD; and measurement-based care to track treatment response and identify ineffective trials sooner (Gill et al., 2012; Husain et al., 2025; Walsh et al., 2024). Wearable-based detection of (hypo)mania and machine-learning models for treatment matching may also be useful and are under early investigation (Lee et al., 2023; Lipschitz et al., 2025).

### 4.5 How treatment is delivered matters

*Medication* was the most frequently discussed positive aspect of treatment, with participants noting that it helped them feel “normal” again. However, frustrations with medication, especially lack of agency related to medication, were also among the most frequently discussed negative aspects, replicating prior research (Warwick et al., 2019). Hospitalization showed the same duality, described by many as traumatic and by others as stabilizing or lifesaving.

That the same treatments were experienced as both helpful and harmful suggests that their value depends partly on how they are delivered as well as what they entail. These findings suggest that implementing practices like shared decision-making, which support patients to participate in treatment selection and planning (Fisher et al., 2016; Renes et al., 2025) may be particularly impactful.

### 4.6 Meaningful identities help sustain people with BD

Participants described religion and, less often, creative pursuits or work/career as sustaining. The importance of role functioning and purpose in recovery is well recognized (Jagfeld et al., 2021; Warwick et al., 2019). Some participants, however, described these pursuits less as role functioning and more as sources of identity and meaning. Care that asks about and supports these identities, rather than treating work or faith only as functional outcomes or cultural factors, may better reflect what thriving means to patients.

### 4.7 Limitations

This research had several limitations that should be considered when interpreting results. First, our sample was highly educated, predominantly White, and English-speaking, and may differ from the general population with BD. Second, recruitment through major academic centers with expertise in BD means our sample may be more care-connected than the general population with BD. Consequently, our findings are likely more transferable to specialty ambulatory psychiatry settings. Third, interviews were conducted by research staff at institutions where many participants received care, which may have tempered reports of negative treatment experiences. Finally, we used a site-stratified sampling approach with within-site selection based on recruitment recency, a strategy that may be susceptible to temporal selection bias.

## 5. Conclusion

Although a rich literature describes lived experience in BD, this multi-site study examined illness experience, treatment experience, and sustaining factors within the same sample. Findings revealed cross-cutting priorities, including: strengthening connectedness, supporting agency, improving access, shortening the path to diagnosis and effective treatment, and supporting meaningful identities. These findings, drawn directly from BD^2^ participants, will guide BD^2^ LHN improvement initiatives that place patients’ priorities at the center of efforts to improve the lives of people with BD.

## Data Availability

All data produced in the present study are available upon reasonable request to BD2.

